# Building Bridges: Perspectives of Healthcare Providers and Key Informants on Developing a Peer Navigation Strategy to Improve HIV Care for Latines in a Priority Jurisdiction for the Ending the HIV Epidemic Initiative

**DOI:** 10.64898/2026.12.01.26369415

**Authors:** Tahilin Sanchez Karver, Maria Camila Restrepo, Diana R. Hernandez, Andrea Rodríguez-Villafañe, Angela Suarez, Walter Saba, Kathleen R. Page

**Affiliations:** Johns Hopkins Bloomberg School of Public Health, Baltimore, MD, USA; La Clínica del Pueblo, Washington, DC, USA; Maryland Latinos Unidos, Baltimore, MD, USA; Johns Hopkins School of Medicine, Baltimore, MD, USA

## Abstract

**Background:** Latines living with HIV (LWH) in the United States face significant barriers to care, not limited to language difficulties, lack of health insurance, and cultural stigma, often resulting in late diagnosis and engagement in care. This study explores healthcare providers’ and key informants’ perspectives on opportunities to establish a peer navigation strategy for LWH and its role in improving HIV care engagement and outcomes.

**Methods:** In-depth interviews were conducted from July 2024 to April 2025 with 15 healthcare providers and 10 key informants with experience serving LWH in Prince George’s County, Maryland (an Ending the HIV Epidemic jurisdiction). Interviews were analyzed using deductive and inductive techniques, identifying key themes related to barriers, facilitators, and opportunities for implementing a peer navigation strategy.

**Results:** Key informants and healthcare providers emphasized the vital role of peer navigators as trusted intermediaries with shared experience who foster sustained care engagement by aiding LWH navigate complex health systems, reduce stigma, and address social determinants of health by connecting LWH to services and resources at the county level. Findings also highlighted a need for establishing opportunities for collaboration across community organizations, leveraging health infrastructure, and expanding Spanish-language outreach for effective peer navigation programming. Despite these opportunities, participants cited challenges such as limited funding, political resistance, and barriers for collaboration between the county and resource-rich neighboring areas for successful implementation of peer-based navigation programs. Our framework synthesizes the role of multi-level peer-based navigation programs on improving HIV outcomes for Latines.

**Conclusions:** Strong support exists for a peer navigation strategy to improve HIV care engagement among LWH. Addressing funding constraints, political barriers, and stigma is critical. Strengthening Latine representation in healthcare and fostering partnerships enhance sustainability and impact. A structured peer navigation model holds promise for reducing disparities in this disproportionately affected community.

## Introduction

The Ending the HIV Epidemic in the US (EHE) initiative is a strategy with the key goal of reducing HIV incidence in the United States (US) by 90% by 2030, with midterm targets such as increasing both the percentage of people living with HIV who are linked to HIV medical care within one month of diagnosis and who are virally suppressed to 95% by 2025 [1]. Considering these goals, urgent attention should be given to the HIV trends of Hispanic/Latine populations [2]. Latines living in the US face profound disparities in HIV burden and gaps in engagement in HIV care. Despite representing only 19% of the US population, Latines accounted for 34% of all new HIV diagnoses in 2024 [3]. The rate of HIV diagnoses among Latines was 4.8 times that of their White counterparts [3]. In 2024, approximately 23% of Latines living with HIV (LWH) had a late HIV diagnosis, 86% were linked to care within one month of their diagnosis, 75% received HIV medical care, and 68% achieved viral suppression [3]. Therefore, continued efforts to strengthen HIV care engagement among LWH are critical to advancing progress toward the EHE 2030 target.

### Sociostructural factors affecting HIV care engagement among LWH

Multiple sociostructural determinants impede HIV care engagement for LWH [4–6], operating across individual, interpersonal, healthcare-system, community, and structural levels. At the individual and interpersonal levels, intersecting social identities and characteristics of LWH in the US such as place of birth [6, 7], race [8], gender identity and sexual orientation [9, 10], health literacy [11], substance use [11], and language proficiency [12–14] can influence engagement in HIV care. These factors intersect with broader social and structural conditions, including socioeconomic and educational disparities [11], food and housing instability [13, 15], stigma [14], and immigration status [13, 14], which create competing social, economic, and healthcare priorities that further constrain sustained engagement in HIV care [13, 14].

These intersecting sociostructural determinants impact HIV care engagement among LWH in numerous ways. Limited English proficiency complicates navigation of the US healthcare system [12–14], and for immigrants, this is further exacerbated by unfamiliarity with complex and fragmented US healthcare systems that differ from those in their countries of origin [14]. Additionally, limited availability of language-concordant care [14], inadequate access to qualified Spanish interpreters [13], and poor-quality patient-provider relationships [14] can further discourage LWH from obtaining HIV care. In fact, according to a Centers for Disease Control and Prevention (CDC) report using 2018-2020 data, 22.6% of LWH reported experiencing discrimination from HIV healthcare providers, commonly feeling that clinicians did not listen to them or treated them with less respect or courtesy than others [6]. In addition to this, HIV- and homosexuality-related community stigma may discourage Latines from disclosing their HIV status, limiting access to social support that could facilitate engagement in HIV care [14, 16, 17]. Moreover, individuals with undocumented status report avoiding healthcare settings [11–14, 18] due to fear of deportation, compounded by uncertainty surrounding policy changes, which also complicates healthcare access [13].

### Opportunities offered by peer-based programs for LWH

Peer navigation interventions have been associated with improvements in HIV quality of care [19] and HIV outcomes [20] among diverse populations, representing a promising strategy to support LWH in the US. Studies have shown that peer navigators support LWH engagement across the HIV care continuum by addressing and lessening the sociostructural barriers to care that they face [19, 21, 22]. Peer navigators provide essential support for LHW by facilitating operational resources within healthcare facilities, such as appointment reminders, while also offering emotional support, building knowledge, and fostering empowerment and self-advocacy skills to adhere to HIV treatment [19, 21, 22]. As a result, peer support helps navigate the care environment. For example, the *Entre Nosotras* intervention for transgender Latinas showed that the integration of culturally informed social events and bilingual peer health educators created trusted spaces, built social support networks, facilitated transportation and navigation of HIV care, as well as insurance, and legal resources to address clients’ medical and social needs [22]. Despite evidence supporting the multifaceted role of peer navigation, gaps remain in understanding how to integrate these programs into existing HIV care systems and tailor them to the specific barriers different LWH experience.

### Prince George’s County – an Ending the HIV Epidemic jurisdiction

Prince George’s County, Maryland represents a critical setting for examining peer navigation interventions for Latine populations. Designated as one of 57 EHE jurisdictions based on having more than 50% of HIV diagnoses occurring within the area [23], the county faces an HIV incidence rate of 24.6 per 100,000 people in 2022, more than double Maryland’s overall rate of 10.6 per 100,000 [24]. This high burden, combined with Latine population growth [25], makes Prince George’s County a location warranting efforts to address the HIV epidemic.

Despite growing evidence supporting peer navigation interventions, limited research has examined how healthcare providers and key informants in high-burden jurisdictions perceive the feasibility, acceptability, sustainability, and potential effectiveness of such approaches specifically for Latine populations. Understanding their perspectives is critical for designing interventions that are both evidence-based and implementable within real-world service delivery systems. This study addresses this gap by integrating healthcare provider and key informant perspectives on peer navigation strategies to improve HIV care engagement and outcomes among Latine populations in Prince George’s County. We explored perceived facilitators and barriers to HIV care among LWH, potential mechanisms through which peer navigation might address these barriers and support facilitators, and key considerations for culturally responsive intervention design and implementation in this high-priority jurisdiction. Drawing on these findings, we developed a multilevel framework as an organizational tool for strategic planning for better HIV care engagement for LWH in Prince George’s County and beyond.

## Materials and Methods

We conducted a cross-sectional qualitative study exploring key informants’ and healthcare providers’ perceptions and experiences regarding opportunities and barriers to establishing an HIV treatment and care navigation and support program for LWH in Prince George’s County, Maryland, US.

### Recruitment and study sample

Participants were recruited by project staff (MCR, DHP, TSK) via email, telephone, or in-person contact. No prior relationship existed between study staff and participants before the commencement of study activities. Among contacted individuals, six (five key informants and one healthcare provider) did not respond or declined participation. During recruitment, study staff described the study objectives and provided detailed information on the study methods. Interviews were conducted one-on-one either in person at a private location in the participants’ workplace, or via telephone or videoconference. After obtaining oral informed consent, each participant was interviewed using a semi-structured, in-depth interview guide containing a series of questions related to their background in community leadership and/or providing HIV services; challenges in HIV service access, engagement and retention among LWH; and perspectives on the feasibility and acceptability of the integration of an HIV navigation and support program for LWH.

All 25 participants included in the study were purposively sampled. The sociodemographic characteristics of the interviewed key informants and healthcare providers are summarized in **Table 1**. Key informants (n=10) were asked to participate if they were 18 years of age or older and had knowledge on HIV services, including financial investments in health equity, and significant involvement in community leadership in Prince George’s County or neighboring counties. The median age for key informants was 48 years (range: 37–71 years). Most of them identified as cisgender women (7/10) and did not identify as Latine (7/10). Key informant’s affiliation included Maryland Department of Health (3/10), Prince George’s County Health Department (2/10), and other neighboring counties’ health departments (2/10). The rest held high-ranking leadership positions in non-governmental organizations in Prince George’s County (3/10). Healthcare providers (n = 15) were invited to participate in the study if they were 18 years of age or older, identified as healthcare professionals or staff with important insights and experience related to HIV treatment and care service provision, and worked in Prince George’s County, Maryland. Healthcare providers had a median age of 37 years (range: 24–76 years). Most healthcare providers identified as cisgender women (11/15) and as Latine (10/15). Their occupation comprised non-clinical and clinical roles including peer navigators, community health workers, and educators (3/15); case managers and counselors (7/10); and nurses and physicians (5/15).

**Table 1.** Overview of sociodemographic characteristics by sampling group: key informants and health care providers.

| Key Informants (n=10) |  | Health care providers (n=15) |  |
| Characteristics | n | Characteristics | n |
|---|---|---|---|
| Age in years |  | Age in years |  |
| Median (range) | 48 (34-71) | Median (range) | 37 (24-76) |
| Gender |  | Gender |  |
| Cisgender women | 7 | Cisgender women | 11 |
| Cisgender men | 3 | Transgender women | 2 |
|  |  | Cisgender men | 2 |
| Identifies as Latine |  | Identifies as Latine |  |
| Yes | 3 | Yes | 10 |
| No | 7 | No | 5 |
| Affiliation |  | Role |  |
| Health department official |  | Non-clinical |  |
| State (Maryland) | 3 | Peer navigators, CHW*, and educators | 3 |
| County (Prince George's County) | 2 | Case managers and counselors | 7 |
| Neighboring county | 2 | Clinical |  |
| Non governmental organization (NGO) leadership | 3 | Nurses and physicians | 5 |

\*CHW: Community health worker

### Data Collection

We conducted one round of interviews between July 2024 and April 2025. Four trained female interviewers with bachelor’s or postgraduate degrees (Master’s or PhD), affiliated with Johns Hopkins University as research assistants and the Principal Investigator, conducted all interviews. The female qualitative researchers identify as Latina/Hispanic and are bilingual, providing the interview in the participants’ preferred language, Spanish or English. Their identities and qualitative research training helped them build rapport with participants during data collection. The interviews, which ranged from 41 to 87 minutes, were audio-recorded and audio recordings were transcribed verbatim in their original language, and for Spanish transcriptions, select quotes were translated to English for the purpose of manuscript development.

The qualitative researchers used semi-structured interview guides, developed with input from community partners, containing questions and probes to explore a series of topics. For key informants, the interviews explored: (1) participants’ background and experience in community leadership; (2) structural challenges in HIV service access, engagement, and retention among Latines; and (3) perspectives on the feasibility and acceptability of integrating a multi-level HIV navigation and support program for Latines. For healthcare providers, the interviews explored: (1) background and experience providing HIV services; (2) individual, social, and structural facilitators and barriers to engaging in HIV care among Latines; (3) types of support needed for HIV service delivery geared toward Latines; and (4) interest in and sustainability of an HIV navigation and support program for Latines.

### Data Analysis

We employed narrative and thematic approaches in our analysis through five overlapping analytic steps: summarizing, coding, data reduction and display, interpretation and recontextualizing, and integration [26]. First, after each interview was completed, we developed a narrative summary (inclusive of field notes) to better engage with the contextual realities described by each participant. These summaries were then used to develop codes for more in-depth analysis. At every stage of the data analysis process, memos were produced by the two coders to capture relevant insights. We held regular meetings throughout data collection, coding, and analysis to ensure a richer conceptualization and understanding of our findings, and to monitor new emerging themes to ensure data saturation. Analysis of the interviews was stratified by key informants and healthcare providers. Findings are presented jointly because of substantial commonality across the two groups, with discrepancies between perspectives highlighted when relevant. Finally, the analysis was grounded in the World Health Organization’s Commission on Social Determinants of Health (CSDH) framework [27], which was adapted to organize and synthesize the emerging themes from the interviews. The Consolidated Criteria for Reporting Qualitative Research (COREQ) was used as reference for data analysis and reporting [28]. All qualitative data were managed using Atlas.ti software.

### Ethical considerations

Approval for the current study was granted by the Johns Hopkins University Bloomberg School of Public Health Institutional Review Board. All participants provided oral informed consent prior to participating in the study. Study staff read and reviewed oral informed consent with participants in their preferred language before any data collection, informing participants about the study’s institutional affiliation, objective, rationale, and methodologies, as well as clarifying any questions about the study and/or participation. Then, study staff signed the document to attest that consent had been obtained orally. All collected data were de-identified to ensure the anonymity of all participants. Most participants received 50 USD for their participation in the study, except for eight healthcare providers and staff whose compensation was limited to 25 USD because their institutional policies restricted the amount they could accept for research participation.

## Results

We identified key themes from our interviews with key informants and healthcare providers, including sociostructural determinants of health influencing the health and wellbeing of LWH, and how they can be addressed by a culturally and linguistically tailored peer navigation and support program. We summarize the findings related to each factor and perspectives on the development of a peer navigation program, along with exemplary quotes, in **Table 2**, and expand on the findings below.

**Table 2.** Summary and thematic quotes on sociostructural factors influencing Latines with HIV and perspectives on a culturally and linguistically congruent peer navigation and support program.

| **Sociostructural Factors** |  |  | **Peer navigation program** |  |  |
| **Domain** | **Brief summary of findings** | **Emblematic quote** | **Domain** | **Brief summary of findings** | **Emblematic quote** |
|---|---|---|---|---|---|
| Health insurance coverage and medical access | • The US health system is perceived as complex and costly, especially for migrants with limited English proficiency.<br>• Barriers include recurrent costs, difficulties navigating insurance, ART-related processes, and difficulties using digital platforms.<br>• Federal and state policies have improved insurance and medical access but barriers for enrollment and gaps in care remain. | *When it comes to applying for [the Maryland AIDS Drug Assistance Program], we encountered that providing proof of income is part of the barriers. (…) We have collected their signatures or documents, et cetera, everything that they need. Then, we fax it. Which, you know, takes certain days to get approved. (...) Sometimes it gets hard because they said something was missing, or the fax was a little blurred, or they didn't receive a document, or asking for additional proof. So that's something that's time consuming because it's us, the patient, and them.*<br>(Case manager, Latine, cisgender woman) | Navigating complex health insurance systems | • Peer navigators help coordinate care, appointments, pharmacy prescriptions, and act as the main point of contact for LWH in the health system.<br>• Peer navigators and case managers facilitate insurance enrollment and navigating bureaucracy. | *[The peer navigators] help them navigate all of this system which is a very extensive and very complex system, and many of them don't know what they are going to do. And these people are trained to help and support them during all of this process. (...) And this is a great support because they don't feel abandoned and they feel guided. Because many don't know what they are going to do, they come from other countries where the health system is different, where they haven't even had medical care.*<br>(Nurse, Latine, cisgender woman) |
| Political will and funding | • Political will is related to federal funding cuts.<br>• Lack of funding creates gaps in HIV service provision.<br>• Perceived disconnect between policymakers and CBOs.<br>• Bureaucratic processes create barriers to accessing funding and implementing HIV programs<br>• Current resources encourage siloing and competition.<br>• Providers feel resignation towards structural barriers | *It seems to me that the greatest challenge for [the navigators] must be, as it is for us, feeling like their hands are tied because there is no way to help them in many of the situations that patients face. (...) The greatest challenge at this time is the lack of government support for these patients (...) Economic resources are not sufficient, and they’re becoming fewer and fewer.*<br>(Nurse, Latine, cisgender woman) | Advocacy | • Need for legislative advocacy at the federal level<br>• The evaluation of a peer navigation program provides evidence for resource allocation<br>• Political accountability and monitoring creates fiscal responsibility | *I think funding is always one, right? So funding is the biggest thing oftentimes. But we can demonstrate that it pays for itself and that it's cost-effective in the long-term. (...) We also see lower transmission rates with this. So I think that a challenge is having the staff to be able to demonstrate this as well. I mean we've demonstrated it before, but it takes time.*<br>(NGO key informant, non-Latine, cisgender woman) |
| Legal status (immigration policies) | • Funding cuts disproportionately affect non-citizen and undocumented LWH.<br>• Stigmatization and discrimination due to legal status compounds HIV stigma.<br>• Fear and mistrust leads to gaps in linkage and engagement barriers.<br>• Immigration process puts LWH in vulnerable situations. | *Latinos feel they have a double whammy. So they're HIV positive and they don't speak English and what's going on right now with politics and so forth. They are aware that living with HIV, that there's a stigma involved with that and there's a stigma for them being Latino and being in this country without documentation, without being legal residents of this country. So it's something that for a lot of them, when you see them come into your office, or if they even come into your office, their morale is very low and so their self-esteem, they're afraid.*<br>(State key informant, Latine, cisgender man) | Legal services support | • Peer navigators are instrumental in finding resources and advocating for non-citizen and uninsured LWH<br>• Legal support is a necessary component of a peer navigation and support program | *Because we work with newly immigrants, we also help guide them and slash navigate them to legal organizations so they can adjust their status in the country. (...) Case managers and [peer navigators] advocate in the Department of Human Services, and the Department of Health when it comes about medical insurance access, medication, so they can understand about legal status. Because, once, one of the patients was denied for [the Maryland AIDS Drug Assistance Program] because they understood that the patient qualifies for Medicaid but the patient did not because he's undocumented.*<br>(Case manager, Latine, transgender woman) |
| Local health department dynamics and cross-county coordination of resources | • Leveraging complementary county services improve HIV and social services coverage<br>• Barriers persist for resource-sharing<br>• Key informants express will for cross-county collaboration<br>• Local health departments are crucial for the successful implementation of HIV programs | *I would say it's definitely a lot of politics involved with them, and I feel like they have a disconnect from the community itself, the health department, at least, and I feel like everyone kind of operates in silos. So the community organizations, we'll partner together amongst one another, right? But we also need the support and the help of the county. We need to see you more than just when we're having a mandated meeting or something like that. It would be nice to communicate and know individuals outside of an email thread, especially being that this is an EHE jurisdiction.*<br>(NGO key informant, non-Latine, cisgender woman) | Partnerships with health departments and CBOs | • Peer navigators connect resources across geographical boundaries<br>• The local health departments prioritizes community-based initiatives and express interest in a country-wide peer navigation program<br>• Partnerships with community and faith-based organizations offer mutual benefits | *I think partnerships are what's made the difference for us. (…) How we end up with a lot of our partnerships is just like, “Here's where we lack. Here's where we can support you. What can we do kind of as a trade off? How can we support one another?*<br>(NGO key informant, non-Latine, cisgender woman) |
| Neighborhood and material conditions | • Basic needs (housing, food, financial security) are essential to HIV care<br>• Rising rent/cost of living drives housing insecurity in PGC<br>• Barriers include food deserts, transportation access, unevenly distributed HIV facilities | *Figuring out their social determinants to see if… is transportation a problem? What is it? The main thing I noticed is transportation, and babysitters and stuff like that, to keep them in care or to get them in care. Some people are like, "Yo no quiero perder trabajo. I need to make my money," type of situation. It is basically figuring out the social determinants of what's going to hold them back from getting what they need to get. And that's what we're doing now, here. We know you got your result, but are you okay? You as a person, put your results to the side. What do you need to help you get yourself into care? Basically looking at it like a holistic care, not just focusing on one thing.*<br>(Community health worker, Latine, cisgender woman) | Connecting to resources and services | • Peer navigators identify and link LWH with local resources to address social determinants of health<br>• Sliding scale payments and reducing HIV care opportunity cost improve access | *And so for me, it's agencies doing their homework. Find these places. (…). Like for us, we did a community map of the places we go. And then we just look and say, "Well, what resources are available? Are there food-based churches? Are there free barbershop haircuts? Are there places where they can take showers? The bus line service. So whoever's in front of us, the ID X, Y, Z. "We have a QR code. We have maybe 75 agencies, here you go." Right there. "You don't have a phone? We'll call right now." And so for me, we have not secured the basic needs. And so until we address all those social determinants, it's not going to work.*<br>(NGO key informant, non-Latine, cisgender woman) |
| Stigma | • Homophobia, machismo, normative views, and other factors are linked to stigma<br>• Stigma is a significant barrier to linkage and retention in HIV care<br>• Fear of judgment and discrimination compromises ART adherence | *So part of our work is dealing with the fears and the fear of stigma. Um, we've had folks who've been disowned, who've been kicked out of their homes. Especially if you’re looking at the Latino and the LGBTQ community, even more so.*<br>(Neighboring county key informant, non-Latine, cisgender man) | Community outreach and advertisement | • Community outreach and advertisement reduce stigma<br>• Peer navigators are key facilitators of outreach efforts and provide sexual health education effectively | *So [our clinic] tries to do a lot of education in the community. We hold events and do community outreach to normalize testing, destigmatize HIV treatment and care, and clarify transmission. It has to be a multifaceted approach to fight against stigma.*<br>(Physician, non-Latine, cisgender woman) |
| Identity | • The Latine community is diverse, and intersecting identities shape HIV care navigation.<br>• Characteristics (race, nationality, gender, sexual orientation, culture, language, age, legal status) shape lived experience<br>• Intersectional stigma makes LWH disproportionately vulnerable. | *The Latino community, like any other community coming into this country, is not monolithic, so having to look at and be respectful of the differences and make sure that we are more client-centered than a whole population. (…) I think we need to be very targeted, very specific so that we are more likely to reach the populations that we're trying to reach versus trying to do a one-size-fits-all.*<br>(County key informant, non-Latine, cisgender woman) | Intersectional approach | • Targeting subpopulation and varied needs of intersecting identities<br>• Prioritize person-centered care<br>• Provider and staff training on cultural competency | *I think is really clear is that exposing people to culturally relevant healthcare work and social determinants, rich healthcare work to the LGBTQ community and the intersections that exist for people who are at highest risk for HIV, it's almost, like, more relevant than telling them like, "This is what this virus does to your body," you know.* (Neighboring county key informant, non-Latine, cisgender woman) |
| Language and culture | • Limited English proficiency is the most mentioned barrier to healthcare<br>• LWH have distinct cultural values: familismo, community-centered, religious | *One thing that we have found just on a cultural basis is that a lot of our patients, they may feel like, “I've been in this monogamous relationship for X amount of time,” particularly in our Latin and Hispanic community. They're a little bit hesitant to go ahead and to get the screening. But one of the things that is helpful for us and our team is that we do look like the community that we serve. So, a good portion of our medical assistants are Spanish speaking. They identify with the culture in addition to our community health workers. So that's there to help have a little bit of ease. And they're there to help us and help me also understand the cultural dynamics within that particular patient population.*<br>(NGO key informant, non-Latine, cisgender woman) | Language and cultural congruency | • A culturally and linguistically concordant program is an adjunct intervention to help with cultural and linguistic barriers<br>• Peer navigators translate, accompany to appointments, and bridge cultures | *[When asked about resources most needed to improve HIV service delivery to the Latine community:] I think having a navigator who can help patients navigate the healthcare system and with appointments, pharmacies, and insurance, who speaks Spanish obviously, it's crucial. Having medical services from providers who speak Spanish. Having lab technicians who speak Spanish, front desk staff who speak Spanish, if the patient is Spanish-speaking, is huge.*<br>(Physician, non-Latine, cisgender man) |
| Socioeconomic position | • Increased vulnerability due to lower socioeconomic status and educational attainment<br>• Not speaking English leads to marginalized position<br>• Work conditions are barriers for retention to care | *Some people do come from countries or pueblos or ciudades, where they didn't either have the opportunity to finish school or didn't go to school at all. They've been put in labor their whole life and then they didn't get an opportunity to actually get a full education. I have come across those cases, which is why a lot of people didn't know what an STI even is, or even HIV, because there was just the lack of education. They've always worked, didn't go to school or they dropped out of school because they had to help, so they didn't get far into the education.* (Community health worker, Latine, cisgender woman) | Financial assistance | • Peer navigators provide support in accessing resources<br>• To improve HIV outcomes, cash assistance is needed in addition to in-kind and voucher resources | *But what they most often complain about is that they don’t have work. Since they don’t have work, they don’t have money. So we have to provide them with a lot of support with transportation when they go to the clinic or when they go to another medical institution they’re referred to, and also with food.* (Nurse, Latine, cisgender woman) |
| Geographic mobility | • Economic integration of the area, migration, and financial vulnerability make LWH highly mobile<br>• Young LWH are especially likely to be lost to follow up<br>• Mobility makes LWH difficult to reach | *They would move for jobs. So they would be in care with me and then I would call them and be like "Hey, you've got to go pick up your meds," and then they would be like "Oh, I'm now in Virginia or Georgia or whatever." So the younger they were, the more unstable and that was across the state, but specifically in these Latino enclaves.*<br>(State key informant, Latine, cisgender woman) | Client outreach and follow-up | • Identify loss-to-follow-up LWH and provide individualized client outreach<br>• Use non-traditional communication channels such as social media<br>• Leverage shared social networks to re-engage individuals in care | *We have patients that have been in care, but then, we no longer are able to reach the patient through their phones. Maybe they changed their phones, or something happens, right? What the navigators do, is they are able to reach to the patients through social media to engage again that patient into healthcare. And being like, "Oh, it's been a while. We haven't seen you. What's going on? Do you need help?"*<br>(Case manager, Latine, cisgender woman) |
| Health literacy | • Low health literacy and lack of knowledge on sexual health are barriers to HIV care and diagnosis<br>• Lack of STI knowledge increase HIV transmission risk<br>• Institutional and structural barriers persist in providing sexual education | *They might be in denial and they may not even know what they have. A lot of people, they don't know like HIV, VIH is, right? But they know what SIDA is, right? So they don't know that there's a difference there.*<br>(State key informant, Latine, cisgender man) | Health education | •Peer navigators provide effective education and support clinical team<br>• Health education combats stigma and prevents HIV transmission<br>• Tailored educational materials are required | *There are many [LWH] who ask, ‘How should I take my medication? I mean, why is it important? Like, if I take it one day, then skip a day, how does that work?’ Unfortunately, they don’t have enough time with their doctors to have that kind of in-depth conversation. That’s why we also help guide them and create a plan so they can take their medications.”*<br>(Peer navigator, Latine, transgender woman) |
| Family and partner support | • LWH avoid disclosing diagnosis, but larger households reduce privacy<br>• Concealing HIV diagnosis creates issues in seeking HIV care, retention and adherence to treatment<br>• Disclosure may cause rejection and displacement<br>• Providers face challenges handling partner dynamics<br>• Improving HIV outcomes for women requires incentives like childcare | *For many of them, even their family members don't know that they are living with HIV. In general, none of them disclose their diagnosis. And other times, [LWH] who are working and want, for example, to rent a room or an apartment [find out that] the landlords have these taboos. Many times [the landlords] don’t want to [rent to them] and just because they are part of the LGBTQ community, they put up barriers. Many times, even within the same family, the mother knows, but the father doesn’t, and so on. They have a lot of problems being accepted, even by their own family.”*<br>(Nurse, Latine, cisgender woman) | Support groups | • Support groups complement the emotional support provided by peer navigators<br>• Support groups for Latines have increased acceptability<br>• Benefits: safe space, combats isolation, learning from peers, education, trust-building<br>• Focus on subpopulations | *[In the support group for the LGBT Latine community], we always have the opportunity to introduce prevention topics with them, to inform them, so that they become aware of all of this. And likewise, it has been a safe space for these people, because we have specific spaces throughout the day where they can share, watch TV, be there, share [amongst each other]. (...) The groups are like moments with friends. We share topics, yes, but mainly it consists of [LWH] talking about their experiences, the challenges they are facing.*<br>(Peer navigator, Latine, transgender woman) |

### Medical access and health insurance coverage

Healthcare providers described the health system in the US as *“complex”* and *“costly,”* especially for migrant populations with limited English proficiency. Both key informants and healthcare providers reported that LWH face recurrent out-of-pocket costs and difficulties navigating insurance claims, prescriptions, pharmacies, and digital healthcare platforms that require high literacy and technology access. Healthcare providers described peer navigators as advocates for LWH within the health system. They viewed peer navigators as a central point of contact between primary care and HIV services who could help coordinate care, schedule appointments, and support the initiation and continuation of ART. Across groups, participants identified assistance with insurance coverage as an important component of a peer navigation program. Insurance enrollment was described as a bureaucratic and time-consuming process further complicated by issues such as immigration status and unstable contact information.

Key informants perceived that federal policies, such as the Affordable Care Act, have improved health insurance access for LWH. Healthcare providers and key informants also highlighted the Maryland AIDS Drug Assistance Program (MADAP) at the state level as a facilitator for access to HIV medication, especially for uninsured individuals. However, both groups felt strongly that gaps in access to primary care for co-occurring conditions, as well as to oral and vision care, continue to threaten the health and well-being of LWH. Furthermore, healthcare providers illustrated how barriers to receiving MADAP, such as requiring proof of income or a stable mail address, persist for the most vulnerable Latines.

### Political will, funding, and advocacy

Across groups, participants described funding as one of the biggest challenges for HIV care provision. Key informants and healthcare providers both reported that political will and the then current political climate were the main drivers of recent federal funding cuts. Several healthcare providers expressed feeling helpless while attempting to work around the resulting gaps in the services across the HIV continuum caused by the cuts, and related services such as primary care, specialized treatment, and social support. Key informants perceived a disconnect between the priorities of policymakers and community-based organizations, with an NGO director stating, *“we’re not going to end the epidemic because nothing’s in alignment.”*

In addition to these funding constraints, both groups identified the federal funding structure as a barrier to HIV programming. They described bureaucratic processes for acquiring and using resources as inefficient, delaying service provision, and creating restrictive conditions that encourage siloed HIV services, obstruct collaboration, and foster competition between organizations. Additionally, key informants noted that short-term funding allocation that depends on political priorities disrupts sustainability.

Healthcare providers and key informants called for legislative advocacy to protect and increase existing funding. They recommended that peer-based programs generate evidence demonstrating their financial and societal benefits to inform resource allocation; as one nurse articulates, *“we save lives, but we also save money.”* Beyond securing funding, healthcare providers emphasized the need for political accountability and monitoring of existing resources to improve fiscal responsibility. However, healthcare providers also expressed resignation about persistent structural barriers. One peer navigator described bureaucratic obstacles to care delivery as *“way above our pay grade,”* noting the *“glass ceilings that we hit when we want to do fantastic things.”*

### Immigration policies and legal status

Key informants and healthcare providers noted that federal funding cuts disproportionately affect undocumented LWH, who already face barriers to accessing medical and social services. As reported by a health department official from a neighboring county, *“if you’re not documented, there’s a limited supply of resources available to you. So our number one challenge is finding resources for folks who are undocumented.”* In addition, both groups reported that discrimination against immigrant LWH, HIV stigma, and mistrust in institutions and authorities within the community contribute to the disruption of linkage and retention in HIV care. Healthcare providers describe that the immigration process often puts LWH in vulnerable situations, with Latines who recently migrated experiencing suboptimal HIV outcomes, leading to more complex medical care needs.

Across groups, peer navigators were described as instrumental in connecting uninsured and undocumented individuals to social and health resources. Additionally, peer navigators helped clients overcome documentation barriers when seeking HIV services, as one peer navigator illustrates: *“even though he didn’t have a Maryland ID, I accepted the letter and a cell phone bill [as proof of address].”* Legal support was also highlighted by both healthcare providers and key informants as a necessary service for the peer navigation and support program.

### Cross-county coordination, and partnerships with health departments and community-based organizations

Key informants noted that cross-county collaboration has been a determining factor for the success of some HIV care services across Maryland, with multiple local health departments coming together for the same goal. Thus, not surprisingly, when discussing opportunities for establishing a peer navigation program, some participants noted that a successful peer navigation program would operate across counties. Neighboring county key informants also expressed a will for cross-jurisdictional partnerships and resource-sharing despite encountering barriers such as funding siloes. As part of this broader coordination effort, healthcare providers mentioned the need for complementing services between counties to secure HIV care coverage for all LWH in Prince George’s County and highlighted the role of peer navigators in connecting resources across geographical boundaries.

Both participant groups emphasized that local health department involvement would be necessary to achieve this level of collaboration in HIV programming. Key informants and healthcare providers described health department engagement as critical for the feasibility of a peer navigation program, while also noting bureaucratic and communication barriers to collaboration. Similarly, a Prince George’s County health department official expressed interest in a peer navigation program for the Latine community and described the department’s prior support of community-based organizations (CBOs) working with this population. As the official explained*, “that’s exactly why we funded [two CBOs working closely with the Latine community], to make sure that they had peers, and they’ve developed models to reach out to the community, so that’s something I think we would continue and we would expand [to the rest of the county].”*

Most key informants also referred to collaboration with community- and faith-based organizations as a successful strategy for HIV service delivery for Latines, which effectively promote integration and social capital sharing while reducing competition for clients. They recommend prioritizing true two-way partnerships with CBOs during the conception and implementation of a peer navigation program. According to key informants, these collaborations allow peer navigation programs to leverage CBO’s complementary strengths, avoid duplicating services, expand access through trusted community networks, and connect clients to services beyond HIV care. In turn, organizations gain a marketable service, resources, and knowledge to support ongoing work.

### Neighborhood and material conditions, and connecting to resources and services

Neighborhood and material conditions influence individuals’ ability to meet basic needs such as housing security, food security, and financial security which are essential to HIV care, according to all key informants and healthcare providers. Key informants in health departments corroborated that EHE prioritizes addressing these social determinants of health through collaborations such as with the Department of Housing. Yet, healthcare providers in the field reported that rising rent and cost of living are some of the drivers for housing insecurity among LWH in Prince George’s County. Both participant groups mentioned additional structural barriers affecting the material conditions of LWH at the neighborhood level, such as food deserts, varying access to public transportation, and unevenly distributed HIV facilities.

Healthcare providers identified the important role of nonclinical care providers, including case managers, social workers, and peer navigators, in LWH continued care engagement by addressing social determinants of health. As one case manager described, they help *“stabilize [LWH] and [so they will] be able to continue with their treatment.”* Key informants and healthcare providers underscored that peer navigators’ experience and local knowledge enhance their understanding of available resources and community needs. Across groups, participants described the peer navigator’s importance in mapping and connecting LWH with community partners who address social determinants of health, such as food banks, and medically tailored meals; shelters and housing assistance programs; and job fairs and literacy programs.

Beyond connecting to resources and recognizing the role of peer navigation strategies, key informants and healthcare providers offered other potential solutions. They suggested providing sliding scale payment options and reducing the opportunity cost of accessing HIV services with flexible clinic hours, telehealth appointments, and clinic incentives. Furthermore, some also reported that geographical barriers to HIV services can also be diminished through initiatives like satellite clinics, community outreach programs, and home ART delivery.

### Stigma, outreach and advertisement

All key informants and healthcare providers identified stigma as one of the greatest barriers to linkage to HIV care, describing persistent community-level stigma and taboos surrounding HIV. Across both groups, participants linked stigma related to sex and sexual health in the Latine community to normative beliefs, religious views, homophobia, machismo, and low health literacy. Moreover, key informants and healthcare providers reported that LWH may face intersectional stigma, making them disproportionately vulnerable. For example, a peer navigator living with HIV stated, *“there’s a lot of disguised transphobia within organizations”* and described how discrimination was compounded by stigma related to being undocumented and homeless. However, one key informant noted that *“homophobia and stigma are alive and well in every community”* and cautioned against *“perpetuating the myth of Latine being more stigmatizing.”*

Healthcare providers also noted that risk factors for HIV, such as drug use and sex work, are stigmatized as well, complicating HIV prevention and treatment. Healthcare providers stated that fear of judgment and discrimination leads to adherence challenges, such as clients hiding their medication or feeling reluctant to visit pharmacies, as well as retention issues, including avoiding health appointments in facilities known for HIV services.

Key informants and healthcare providers mentioned strategies to combat stigma, including health messaging, health advertisements, and consistent community outreach. They highlighted community events as opportunities to expand testing, linkage to care, and education; improve public perception of organizations; and meet people where they are at. As one physician described, health fairs and community outreach are part of a *“multifaceted approach against stigma.”* Across groups, participants identified peer navigators as well positioned to support these outreach efforts because their close link with the community bypasses feelings of mistrust. Key informants and healthcare providers also stated that peer navigators can address stigma by providing sexual health education at both the community and individual level through culturally and linguistically tailored strategies.

### Identity, language and culture

Key informants and healthcare providers described the Latine community as diverse and emphasized that race, nationality, gender, sexual orientation, culture, language, age, and legal status shape individual’s lived experience and navigation through the HIV care continuum. Across both groups, limited English proficiency was noted as a common barrier to accessing healthcare and support services, including scheduling appointments and reading clinic documents. Both groups also described distinct cultural values and family and partner dynamics among Latines, often rooted in community and religion, that might differ from US cultural norms.

Key informants and healthcare providers stated that a peer navigation program would be an adjunct intervention to help with cultural and linguistic barriers. They explained that peer navigators could complement bilingual health services by acting as cultural brokers, accompanying LWH to health or social services appointments, and translating at services outside health facilities. To ensure cultural and linguistic competency, most key informants and healthcare providers preferred a peer navigation program tailored for Latines. In contrast, one key informant who works at Prince George’s County health department preferred an inclusive program open to other racial and ethnic groups, a consideration for future collaboration with the health department for the implementation of the program.

### Socioeconomic position and mobility

Key informants and healthcare providers described that LWH might face more barriers to HIV care due to lower socioeconomic position, including “*income that falls below the poverty line*” and lower educational attainment. Both groups noted that working conditions create additional barriers to retention in care, including multiple jobs, unreliable schedules, and hourly positions without benefits. As a result, key informants and healthcare providers identified transportation and financial assistance, food vouchers, and support accessing social resources as key peer navigation program components.

Key informants described high geographic mobility among LWH, driven by the economic integration of the District of Columbia, Maryland, and Virginia region, as well as by migration and financial vulnerability. Key informants noted individuals moving across county and state borders for work, services, and housing: *“Our people travel, and people just don’t stay in one place; they work and live all over.”* Both groups highlighted young LWH and recently immigrated LWH as especially mobile and prone to loss to follow-up. This is why key informants and healthcare providers describe some LWH as *“difficult to reach,”* who change phone numbers often, may not have a stable address, or have unreliable access to the internet. According to both groups, peer navigators are key in reaching this population through non-traditional ways of communication, including social media (Instagram, Facebook) and messaging apps (WhatsApp). Key informants and healthcare providers emphasized peer navigators’ role in identifying individuals lost to care and contacting hard-to-reach LWH by leveraging shared social networks and contacts in the community. As an NGO key informant said, *“Navigators will know though how to reach [LWH], which is, I think, the key part.”*

### Health literacy and health education

Healthcare providers described low education attainment as contributing to difficulties understanding health information, affecting health literacy and sexual health knowledge. As one nurse stated, *“the main challenges often stem from a lack of information on the part of patients”,* referring to how limited knowledge of STIs can increase HIV risk. Key informants and healthcare providers emphasized sexual health education as central to improving HIV care for LWH: they described its benefits as reducing HIV stigma, encouraging testing and treatment, and preventing further transmission. Both groups identified education as one of the main functions of peer navigators. They noted that peer navigators should provide education beyond the clinic, including at community outreach events, support groups, and community centers. Key informants and healthcare providers also emphasized that sexual health information for LWH must be available in Spanish, culturally diverse, inclusive, and feature Latine representation. Both groups described peer navigators as especially effective educators due to their shared lived experience and ability to make information actionable. Healthcare providers also noted that peer navigators can help address time constraints in clinical settings by providing education that clinicians may not have time to deliver.

Despite agreement on the importance of education, key informants and healthcare providers identified institutional barriers to providing sexual health and STI prevention education. A case manager at the local health department explained that leadership has created barriers for sexual health promotion and prevention initiatives in the past because they *“had no interest in it, and didn’t think it was important.”* Similarly, a state health department official said government agencies may not support, or may remove funding from programs related to *“taboo”* subjects such as HIV, sexuality, and drug use.

### Family and partner support, and support groups

Key informants and healthcare providers described how social networks, including dyadic and familial relationships, shape HIV outcomes for LWH. Both groups reported that LWH often avoid disclosing their diagnosis to household members to prevent HIV-related stigma and, in some cases, stigma related to sexual orientation. However, according to both key informants and healthcare providers, larger households reduce privacy and make concealment difficult. Healthcare providers noted that non-disclosure may hinder HIV care, lead to hiding medication, and contribute to psychological distress. On the contrary, they also reported that disclosure may lead to discrimination, family rejection, and even housing insecurity.

Consequently, across both groups, culturally and linguistically congruent support groups emerged as a successful strategy for complementing peer navigation. Key informants and healthcare providers expressed that support groups create networks of support, combat isolation, facilitate peer learning and education, and build trust between the community and the hosting institution. As one healthcare provider noted, LWH need *“more groups that look like them.”*

Healthcare providers also reported maneuvering complex partner dynamics when serving LWH. They perceived Latine women as having greater fear of disclosing HIV status, greater risk of acquiring HIV from partners, and limited ability to question their partner’s sexual behavior. Key informants and healthcare providers highlighted the need for peer navigation and provider training on identifying and responding to domestic violence. Furthermore, both groups noted that Latine women seeking sexual and reproductive health services often attend appointments with children or partners. Key informants and healthcare providers described the lack of childcare as a common barrier to HIV care retention for Latine women with HIV and noted peer navigators could address such barriers through resource mapping and referrals to childcare options. Alternatively, they suggested clinic-based childcare as an incentive for HIV care.

### The role of health facilities and HIV services in improving HIV outcomes for Latines

Notwithstanding, key informants and healthcare providers underscored the role of health facilities and HIV services in improving HIV outcomes for Latines. Key informants and healthcare providers proposed strategies that health facilities and HIV services could use to strengthen care for LWH and described how peer navigation programs could amplify these efforts. Both participant groups also discussed considerations for implementing a peer navigation program within existing health services, including available resources, priority settings, integration of peer navigators, program acceptability, and sustainability.

### Opportunities within existing health services for a peer navigation model

Key informants agreed that a peer navigation program should be embedded within the existing network of organizations, programs, and health services in Prince George’s County, including primary care providers, federally qualified health centers, CBOs, health department programs, and social services. Key informants noted that peer navigators could draw from these organization’s unique strengths while also adding value by facilitating cooperation and expanding their reach to the Latine community.

Key informants and healthcare providers highlighted two priority settings for the navigation program: emergency care and private providers. According to a health department official, these settings diagnose the highest share of HIV cases in the state of Maryland. Both groups explained that urgent and emergency care settings may reach Latines who haven’t established a medical home or who have limited health insurance, creating opportunities for linkage to HIV care that can be utilized by peer navigators. Key informants and healthcare providers also perceived that private providers often lack knowledge of community-based and local resources, which peer navigators would help bridge, addressing LWH’s social needs. Additionally, both groups noted that primary care providers and other non-infectious disease specialists could benefit from training on HIV prevention and treatment, a marketable service.

Healthcare providers emphasized that successful integration of a peer navigation program into existing health facilities in Prince George’s County would require teamwork and *“comradery”* among healthcare providers and peer navigators. Healthcare providers highlighted the importance of bidirectional and streamlined communication to support effective care, share information about client’s health status and needs, and avoid duplicated efforts and service silos. Key informants recommended establishing clearly defined roles for peer navigators and ensuring that healthcare providers understand their scope of work and value.

### Strategy: Adopt a whole-person approach and integrative care model

Both key informants and healthcare providers stressed the importance of whole-person care and described how peer navigators could support this approach. They suggested integrating peer navigation with primary care services to avoid *“siloing the HIV.”* Both groups also referred to a *“syndemic approach”* that addresses interconnected epidemics and comorbidities, including sexually transmitted infections, diabetes and cardiometabolic diseases, cancer, and mental, oral, and visual health. According to a CBO director, linking the community to healthcare services beyond HIV could also increase the acceptability of a peer navigation and support program. Furthermore, key informants and healthcare providers recommended making the program status-neutral to support an integrative care model and reach both Latines at higher risk of HIV and those diagnosed with HIV.

### Strategy: Improve patient-provider communication and affective care

Key informants and healthcare providers described patient-provider relationships as central to HIV care for LWH. They identified several strategies to strengthen these relationships, including training providers on emotional and relational strategies, ensuring the confidentiality and privacy of communications with LWH, and promoting cultural and linguistic congruence between providers and clients. Key informants and healthcare providers also highlighted the role of peer navigators in building rapport with LWH through trust. According to both groups, peer navigators build trust through shared lived experience and common identities, and spend the most time with the clients. Key informants and healthcare providers also noted that peer navigators can subvert patient-provider power dynamics because they approach clients as peers rather than authority figures. Across groups, participants emphasized that peer navigators can act as mediators between clients and clinical healthcare providers. As one nurse explained, “*they make our jobs easier as the clinicians (…) [LWH are] more at ease and then we can come in with the clinical piece*”.

### Latine representation and community involvement

To support program sustainability, key informants and healthcare providers recommended *“drawing people from the community”* and training them as peer navigators. They also emphasized the importance of Latine representation at the leadership level in program design. Key informants noted that this approach aligns with the prioritization of community involvement in HIV programming within the Maryland and Prince George’s County health departments, as well as neighboring counties. One state-level key informant explained that substantial effort is dedicated to engaging communities, including Latine communities, in shaping services provided by the Infectious Disease Prevention and Health Services Bureau, stating, *“that’s how we’re going to end the HIV epidemic in Maryland”.* Additionally, to support peer navigator retention, key informants and healthcare providers suggested providing mental health support, assigning feasible caseloads, and ensuring adequate compensation, benefits, and flexible work hours.

### A multi-level peer-based navigation and support program

**Table 3** provides recommendations for designing and implementing a culturally and linguistically tailored peer navigation program based on the study’s major findings. Additionally, **Figure 1** presents a conceptual overview of the paper’s key findings on a peer navigation and support program for LWH as a multi-level intervention. The sociostructural determinants of health influencing LWH are categorized under three levels: the macro level of federal and state policies and governance; the mesa level encompassing community, institutional, and local circumstances; and the micro level of individual and interpersonal interactions. Any given factor can be present at several levels simultaneously and can also interact with and influence factors in other levels. In our framework, we situated health facilities and sexual health services in an intermediary role, creating a protective buffer between the sociostructural determinants of health and health outcomes for LWH. Finally, the peer navigation and support program intervenes on every level of the determinants of health and HIV services, complementing the existing health infrastructure in mitigating inequities in testing, diagnosis, linkage to care, ART adherence, and viral suppression.

**Table 3.** Implications of findings for establishing a culturally and linguistically tailored peer navigation program for Latines with HIV.

| **Key finding** | **Implication for program design** |
|---|---|
| Helping LWH navigate the health system, insurance, costs, payments, and coordination of health services is time-consuming. | Peer navigators should be supported by other non-clinical providers, such as case managers and care coordinators, in helping LWH navigate HIV services. |
| Fragmented services and competing funding arrangements complicate collaboration. | Embed navigators within existing services, with clear roles, reciprocal partnerships, and bidirectional communication. |
| Evidence of the cost-effectiveness of peer navigation programs can further advocacy efforts and support resource allocation for programs for LWH. | Peer navigation programs require funding and human resources for program evaluation. |
| Less medical and social resources are available to undocumented LWH. | Map services that are available to individuals regardless of legal status, including affordable legal support. |
| Clients move across jurisdictions, while services and funding remain geographically constrained. | Establish cross-jurisdictional referral pathways and clarify service eligibility. |
| HIV facilities are unevenly distributed across the county, increasing the opportunity costs of accessing care for some LWH | Incorporate satellite clinics, community outreach programs, and home ART delivery, and telehealth appointments. |
| Sexual health and HIV stigma are pervasive in the Latine community. | Have peer navigators do community outreach and provide sexual health education. |
| Navigators cannot overcome resource shortages or restrictive policies alone. | Adopt a whole person approach by pairing navigation with accessible health and social services, organizational support, mechanisms for escalating unmet needs, and financial assistance. |
| Family and community relationships are important sources of support but can raise concerns about disclosure and potential rejection. | Offer confidential, individualized support and optional peer groups without assuming family involvement is safe or desired. |
| LWH are geographically mobile and hard to reach. | Embed navigators in emergency care and private provider settings to reach more LWH. |
| Connecting LWH and at-risk LWH to healthcare services beyond HIV increases acceptability in the community. | Add peer navigators to integrative care models that incorporate HIV care into primary care and addresses related comorbidities, and adopt a status-neutral approach. |
| Shared experience and cultural and linguistic concordance are foundations for trust | Define what “peer” means and tailor support to clients’ identities, circumstances, and preferences to reflect diversity in the Latine community. |
| Including the community increases the acceptability, reach, and sustainability of HIV programming | Train and hire individuals from the community for the sustainability of the peer navigation program. |
| Lack of Latine representation perpetuates barriers. | Culturally and linguistically appropriate care requires hiring Latines at all levels, including providers and leadership. |

**Figure 1.**
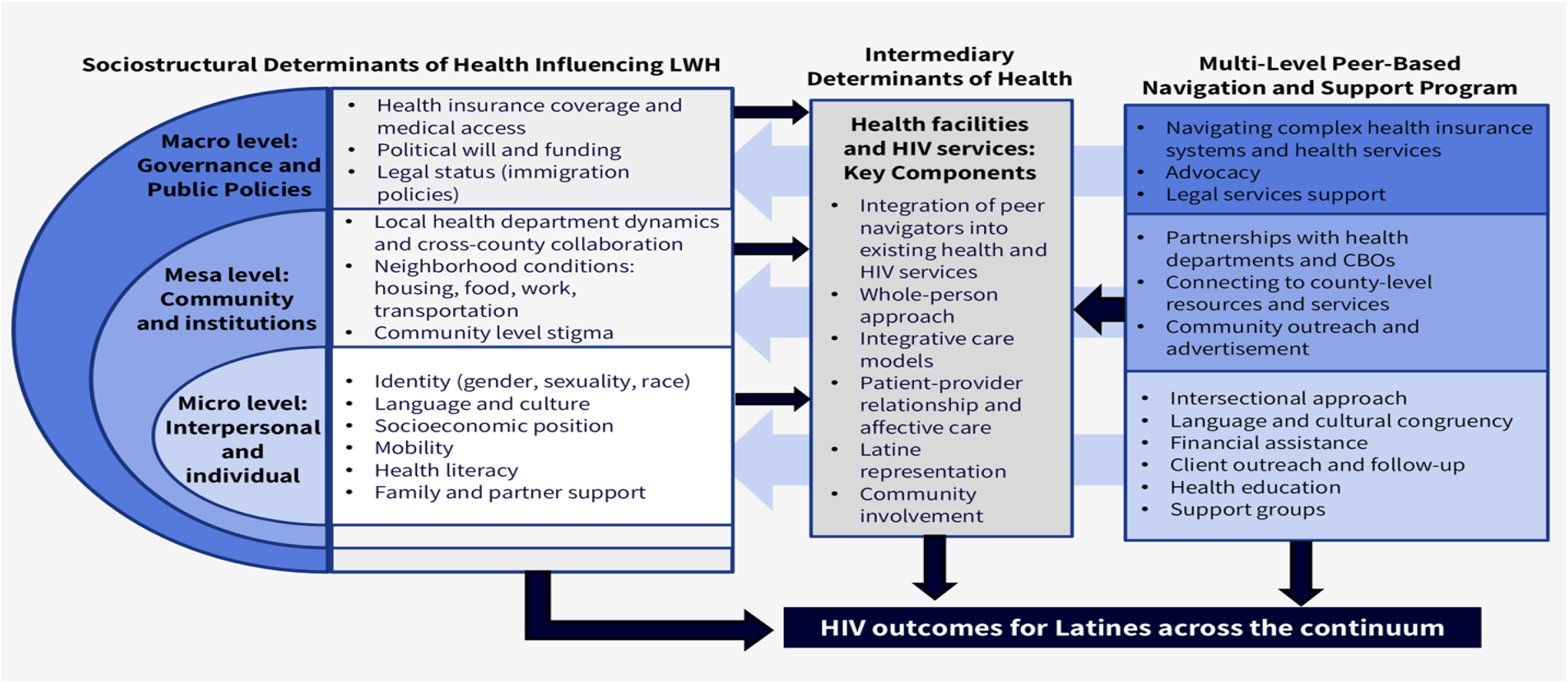
The role of a multi-level peer-based navigation and support program on improving HIV outcomes for Latines.

## Discussion

HIV engagement among Latines is shaped by interconnected societal, institutional, community, interpersonal, and individual factors, as demonstrated in the above-mentioned multilevel framework. Key informants and healthcare providers identified barriers to HIV care related to immigration and legal status, healthcare access, socioeconomic conditions, language, stigma, and discrimination, consistent with the sociostructural factors described in the literature [6–10, 12–15]. Both key informants and healthcare providers consistently viewed peer navigation as a strategy capable of addressing barriers across the macro, mesa, and micro levels simultaneously, to improve healthcare for LWH [19, 21, 22]. Simultaneously, they also situated peer navigation within the broader context needed to sustain it, laying out the system-level conditions that must be in place for peer navigation to operate effectively and respond to the multilevel barriers faced by LWH.

Our micro-level findings underscore that improving HIV care engagement among Latines requires attention to the relational and interpersonal context and the individual conditions in which care occurs. This is particularly important given prior evidence of healthcare discrimination among LWH [13], as experiences of discrimination, stigma, and cultural or linguistic discordance may shape whether individuals perceive healthcare settings as trustworthy and responsive to their needs [4, 6, 13, 14]. Our findings build on this literature by positioning peer navigation as a potential strategy for addressing these relational dimensions of care, taking special care to leverage social networks as a source of support, while mitigating challenging aspects such as fear of disclosure and stigma. This is consistent with previous studies demonstrating that culturally and linguistically responsive peer interventions can provide emotional and informational support and strengthen empowerment and self-advocacy [19, 21]. However, cultural responsiveness should extend beyond language concordance. The diversity of Latine communities across the entire US, including differences in migration experiences, country of origin, gender and sexual identity, family dynamics, and social circumstances, suggests that effective peer support must be responsive to intersecting identities and lived experiences rather than assuming a general Latine experience [13, 15, 29, 30]. Importantly, consistent with previous literature discussed in other studies [11–14], our results emphasized how income, education level, occupation, and social class shape LWH’s engagement in HIV care, by creating competing priorities with HIV care, high mobility, and reduced health literacy. A peer navigation and support program may help mitigate their immediate effects on care management by identifying unmet needs, providing tailored health education, outreach to loss-to-follow-up clients, and linking to programs that provide financial assistance [19, 21, 22]. Thus, within our multilevel framework, peer navigation is valuable at the micro level as it strengthens the social and relational environment surrounding HIV care, complementing rather than replacing, culturally responsive patient-provider relationships and broader sources of social support, while mitigating rather than eliminating, the broader socioeconomic conditions underlaying these challenges [19].

Furthermore, our mesa-level findings suggest that improving HIV care engagement may depend on reducing community stigma, increasing the availability of services, as well as improving how existing services are connected, coordinated, and communicated. This distinction is particularly relevant in Prince George’s County, where key informants identified multiple healthcare, social service, governmental, and community-based resources while simultaneously describing fragmentation, funding silos, and limited coordination across organizations and jurisdictions. Thus, the implication for peer navigation is not necessarily to create an additional layer of services, but to strengthen the connections among those already existing and available resources. This is where the role of peer navigators extends beyond clinical settings to the broader community context. As members of and with trusted connections to the communities they serve, peer navigators also further extend the reach of healthcare and social services, by creating opportunities for greater community-based outreach and HIV education. In addition, peer navigators could also help address HIV-related stigma in the community and engage LWH who may otherwise remain disconnected from available resources and support [10, 14]. Within our multilevel framework, peer navigation at the mesa level should therefore be understood not only as helping access to HIV care, but also as a strategy for strengthening connections between the communities and services systems and improving how the system responds to LWH’s needs.

In the macro-level, for LWH to engage in HIV care, HIV care services must be available and accessible, and they need to navigate the complex health system. Peer navigators can support LWH by helping them navigate this system and connecting uninsured and undocumented LWH to social, legal, and health resources. Additionally, navigation programs can contribute indirectly to structural change through partnerships, community representation, program evaluation, and evidence that can inform advocacy and resource allocation [31]. However, highlighting the limits and challenges of expecting peer navigation to compensate for structural inequities is very important. Immigration and health policies, funding priorities, and broader governance structures determine the availability and accessibility of many of the resources to which navigators can connect LWH to. Thus, although peer navigators may help individuals navigate the consequences of structural barriers, they cannot independently remove the conditions that produce them. This is a critical distinction: peer navigation should complement, rather than substitute for policy and system-level change [21].

In addition to identifying factors influencing LWH’s engagement in HIV care across different levels, we also identified strategies for peer navigation program implementation. Healthcare providers and key informants emphasized the need to embed peer navigators within systems of care rather than having them work complementarily or in isolation, thereby allowing them to bridge otherwise fragmented care organizations, services, and providers. Embedding a peer navigation program within existing health and community infrastructure could allow navigators to function as a point of continuity across otherwise disconnected systems, while partnerships with CBOs, health departments, and neighboring jurisdictions could extend the program’s capacity beyond what any single organization alone can provide. Strategies such as shared learning communities can facilitate the integration of peer navigators with healthcare providers, staff, researchers, and community constituents by fostering a supportive learning environment that encourages communication and resource sharing [32, 33]. A stand-alone peer navigation program could risk reproducing the same fragmentation identified in our findings and other studies on peer navigation programs [19, 21, 22], whereas an integrated model with clearly defined roles, bidirectional communication, and mechanisms for cross-organizational referral and coordination may strengthen continuity of care [21, 31, 34–36]. Thus, a peer navigation program should not be conceptualized as a patient-support strategy only, but rather as a strategy capable of intervening on sociostructural factors.

This manuscript offers a structured synthesis of observations that key informants and healthcare providers have perceived through their own professional experience but may not have previously seen organized in a systematic manner. By bringing together both high-level and day-to-day perspectives, the framework identifies essential components of peer navigation as a multilevel intervention tailored to LWH, while also highlighting facilitators, barriers, and implementation considerations relevant to establishing a peer navigation program. At the same time, we present opportunities to make these findings actionable across multiple levels. By identifying sociostructural barriers that Latines face in accessing healthcare, the framework provides guidance for adapting peer-based interventions to better serve Latine communities. Importantly, it encourages consideration of the intervention’s potential impact across levels, rather than focusing solely on proximal and individual determinants of health. In doing so, the framework may help leaders and decision makers of HIV service organizations and healthcare facilities to reflect on their role as intermediary determinants of health. These institutions can either reproduce existing barriers or act as protective factors that buffer the effects of sociostructural conditions on HIV-related outcomes.

Our findings have important implications for the federal EHE initiative efforts in Prince George’s County, where sociostructural barriers may limit progress across each EHE pillar (i.e., diagnose, treat, prevent, and respond) [1]. Our findings further align with previous literature suggesting that a peer navigation program could be effective not only because peers help patients navigate a complex healthcare system, but because it bridges structural inequities, and cultural contexts through trusted, shared lived experiences and relationships [21, 22]. However, our findings suggest that peer navigators cannot do it all and achieving EHE goals will require more than improving individual navigation through care. Fragmented services, unstable funding, immigration-related barriers, and limited bilingual capacity can constrain the systems in which peer navigators operate for LWH. Thus, culturally congruent peer navigation should be integrated within a broader whole-person and status-neutral EHE strategy [1]. This strategy must build bridges across healthcare, social services, and community-based systems to strengthen cross-sector coordination and addresses the structural conditions affecting HIV care engagement among Latines in Prince George’s County.

### Strengths and Limitations

This study has several strengths. We interviewed a diverse group of key informants, which allowed our team to capture rich perspectives of the current landscape of HIV service provision for Latine communities in Prince George’s County and neighboring counties. However, an important limitation to acknowledge is that key informants who agreed to participate in this study might have increased interest in addressing the needs of Latine populations and might be more partial towards community-based interventions. Consequently, their perspectives might not accurately reflect and represent the perspectives of all HIV-involved leadership in Prince George’s County. Regarding our study population, the majority of healthcare providers worked at a federally qualified health center serving the Latine community. A wider variety of providers from workplaces such as private clinics, urgent care centers, and specialized clinics would provide a more comprehensive picture of the views of Prince George’s County providers on peer navigation. Nevertheless, this was also a strength, because most of them had experience working alongside peer navigators and could provide rich insights into the acceptability, feasibility, and integration of a peer navigation program in the clinical space. Finally, we acknowledge that not presenting the perspectives of LWH is a limitation. While we value the community’s perspective and conducted in-depth interviews with LWH engaged in care, we aimed to create a framework through the lens of decision makers and people who provide services day-to-day to our population of interest to better understand facilitators and barriers for the establishment of a peer navigation program. Nonetheless, we will disseminate future findings that center the experiences of LWH and their reflections regarding a peer navigation and support program.

## Conclusion

Health care providers and key informants in Prince George’s County perceive the establishment of a culturally and linguistically congruent peer navigation program tailored for LWH as potentially feasible, acceptable, and sustainable, though challenges remain. They visualize peer-based programs as a multilevel strategy capable of intervening on sociostructural factors to improve HIV outcomes among LWH. Advancing EHE goals in Prince George’s County still requires implementing peer-based strategies within a coordinated, whole-person approach while addressing the structural conditions that peer navigators alone cannot help LWH overcome. Our framework can help HIV services, organizations, and community partners identify where peer navigation can enhance existing systems, where greater cross-sector coordination is needed, and where structural barriers require action beyond the scope of peer support. Future research should continue to center the local context in which HIV care is provided for LWH, while examining how community needs, service environments, and structural conditions shape the integration of a peer navigation program and its effectiveness in improving HIV outcomes among LWH.

## Acknowledgements

The authors wish to thank the participants in the research, both key informants and healthcare providers, for their willingness to openly share their experiences, perspectives and opinions. In addition, the authors would like to thank Ms. Andrea Flores Umanzor for her support in aiding our literature review.

## Data Availability

Data requests will be reviewed and may be made available upon reasonable request to the corresponding author. The Johns Hopkins Bloomberg School of Public Health Institutional Review Board oversaw this study and will oversee any data request processes.

## Contributions to current work

### Conceptualization

Tahilin Sanchez Karver, Angela Suarez, Walter Saba, and Kathleen R. Page.

### Funding acquisition

Tahilin Sanchez Karver.

### Data curation

Tahilin Sanchez Karver, Maria Camila Restrepo, and Diana R. Hernandez.

### Investigation

Tahilin Sanchez Karver, Maria Camila Restrepo, and Diana R. Hernandez.

### Methodology

Tahilin Sanchez Karver, Maria Camila Restrepo, and Diana R. Hernandez.

### Formal analysis

Maria Camila Restrepo, Diana R. Hernandez, Andrea Rodríguez-Villafañe, and Tahilin Sanchez Karver.

### Writing– original draft

Tahilin Sanchez Karver, Maria Camila Restrepo, Diana R. Hernandez, and Andrea Rodríguez-Villafañe.

### Writing– review & editing

Tahilin Sanchez Karver, Maria Camila Restrepo, Diana R. Hernandez, Andrea Rodríguez-Villafañe, Angela Suarez, Walter Saba, and Kathleen R. Page.

